# Pulmonologist Access and Geographic Variations of Idiopathic Pulmonary Fibrosis Mortality in the United States

**DOI:** 10.64898/2026.12.17.26369424

**Authors:** Emmanuel Narteh Aklie, F. Benjamin Zhan

## Abstract

Idiopathic pulmonary fibrosis (IPF) is a fatal lung disease whose care depends on pulmonologists, who are concentrated in metropolitan areas. This study examined how spatial access to pulmonologists relates to county IPF mortality in the United States, and whether the common practice of analyzing only counties with reportable death counts distorts that relationship. Underlying-cause IPF deaths for 2018 to 2024 were obtained from CDC WONDER for 3,131 counties and compared with age-standardized expected deaths. Access was measured with an enhanced two-step floating catchment area (E2SFCA) model linking 10,007 pulmonologists in 2021 Medicare data to 84,781 census tracts. Negative binomial models treated suppressed counts of 1 to 9 deaths as censored, and a Bayesian BYM2 model accounted for spatial dependence. Half of all counties (50.8%) had suppressed or zero counts, and only 15.8% of the lowest-access counties were reportable, compared with 75.9% of the highest-access counties. Restricting the analysis to reportable counties produced an apparent 17% excess mortality in the lowest-access quartile (mortality rate ratio [MRR], 1.17; 95% CI, 1.09 to 1.25). With all counties retained, the lowest-access counties instead recorded lower mortality after adjustment for social vulnerability and rurality (MRR, 0.92; 95% CI, 0.87 to 0.98), confirmed by the spatial model. Nonmetropolitan counties had modestly higher mortality (MRR, 1.06), and unexplained excess risk clustered in the Four Corners region, the Great Lakes, the Carolinas, and south Texas. Discarding suppressed counts can manufacture a spatial health disparity, and lower recorded mortality where specialists are scarce is consistent with underdiagnosis of IPF.

---

**Keywords:** idiopathic pulmonary fibrosis; spatial accessibility; E2SFCA; data suppression; Bayesian disease mapping; health geography

## 1. Introduction

Idiopathic pulmonary fibrosis (IPF) is a chronic, progressive lung disease in which scar tissue accumulates in the lungs for unknown reasons. It affects an estimated 150,000 to 300,000 people in the United States and has no cure (Fan et al., 2026). Management depends on sustained care from a pulmonologist, including diagnosis with high-resolution computed tomography, antifibrotic therapy that slows the decline of lung function, and evaluation for lung transplantation (King et al., 2014; Raghu et al., 2015; Raghu et al., 2018; Richeldi et al., 2014). IPF is often misdiagnosed at first, and delayed access to specialty care is associated with shorter survival (Lamas et al., 2011). Patients who cannot reach a pulmonologist risk later diagnosis, delayed treatment, and reduced access to transplant centers (DeDent et al., 2022).

Access to care is a recognized social determinant of health (World Health Organization, 2008), and pulmonologists are unevenly distributed. Fewer than 40% of rural adults live within 10 miles of a pulmonologist, compared with 97.5% of urban adults (Croft et al., 2016), and rural supply has not kept pace with urban supply (Evans et al., 2025; Eskandari et al., 2026). Evidence on rural IPF outcomes is mixed. A case series documented diagnostic and referral disparities among rural patients (DeDent et al., 2022), whereas a registry analysis found no excess risk of death among rural patients with interstitial lung disease (Furuya et al., 2022). Registries include only patients who reached specialist centers, so population-based mortality data are needed to see the whole map. County-level IPF and interstitial lung disease mortality varies widely across the United States (Dwyer-Lindgren et al., 2017), but whether that variation tracks access to specialists has not been examined nationally with a spatial measure of access.

Two methodological problems stand between the question and an answer. The first is measurement of access. Counting specialists inside county boundaries treats each county as a closed container, ignores travel across county lines, and misclassifies small counties next to well-supplied cities. Floating catchment area methods address this by relating supply to the population that can reach it, and the enhanced two-step floating catchment area (E2SFCA) method adds distance decay within the catchment (Luo & Qi, 2009; Luo & Wang, 2003; Wang, 2012). The second problem is data suppression. CDC WONDER, the most widely used source of US county mortality data, suppresses any count from 1 to 9 for confidentiality (Centers for Disease Control and Prevention, National Center for Health Statistics, 2026). For a rare cause of death such as IPF, most rural counties fall below that threshold. The usual response is to analyze only counties with reportable counts. Because inclusion then depends on the outcome itself, this practice can induce selection bias (Hernán et al., 2004), and censored-data methods have been proposed as an alternative (Quick, 2019). Whether the conventional practice changes substantive conclusions about access and mortality has not been shown.

This paper addresses both problems. Its objectives were (1) to measure spatial access to pulmonologists for every US county with an E2SFCA model; (2) to estimate the association between access and age-standardized IPF mortality while retaining counties with suppressed counts through a censored likelihood; (3) to show how restricting the analysis to reportable counties changes that association; and (4) to map the geography of IPF mortality that remains after accounting for access, social vulnerability, and rurality.

## 2. Data and methods

### 2.1 Study design and outcome

This was an ecological study of US counties. Deaths with IPF as the underlying cause (ICD-10 code J84.1, other interstitial pulmonary diseases with fibrosis) were obtained from the CDC WONDER Multiple Cause of Death database for 2018 through 2024, pooled across years and grouped by county of residence, with zero and suppressed values shown (Centers for Disease Control and Prevention, National Center for Health Statistics, 2026). Pooling the 7 years before applying the suppression rule maximizes the number of counties with reportable counts. Each county was classified as reported (10 or more deaths), suppressed (1 to 9 deaths), or zero. Connecticut was excluded because its population estimates for 2022 to 2024 are published for planning regions rather than counties, and 4 counties whose FIPS codes changed during the period were excluded because their age-specific populations could not be matched, leaving 3,131 counties. Because the study used only publicly available, deidentified, aggregate data, it did not constitute human subjects research.

### 2.2 Expected deaths

IPF mortality rises steeply with age (Harada et al., 2025), so comparisons between counties must account for age structure. Expected deaths were computed by indirect standardization:

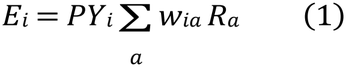

where *PY_i_* is the person-years of county *i* for 2018 to 2024 from CDC WONDER, *W_ia_* is the share of the county population in age group *a* (mean of the July 2020 to 2024 Census Bureau county population estimates), and *R_a_* is the national IPF death rate in age group *a* for 2018 to 2024, using 10 age groups (US Census Bureau, 2025). The ratio of observed to expected deaths is the standardized mortality ratio (SMR).

### 2.3 Spatial access to pulmonologists

Pulmonologist supply came from the 2021 Medicare Physician and Other Practitioners by Provider file, which lists every clinician who billed Medicare Part B for 11 or more beneficiaries, with practice ZIP code and number of beneficiaries served (*Centers for Medicare & Medicaid Services Data*, 2026). Of 10,353 clinicians with the specialty “Pulmonary Disease,” 10,007 (96.7%) were located at the internal point of their practice ZIP Code Tabulation Area (US Census Bureau, 2023), giving 2,588 supply locations. Demand was the 2020 census population of 84,781 populated census tracts, located at their population-weighted centers (United States Census Bureau, 2020).

Access was measured with the E2SFCA method (Luo & Qi, 2009), using a continuous Gaussian distance-decay function:

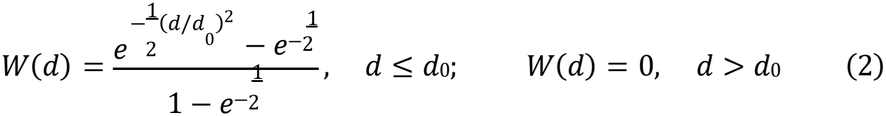

In the first step, a supply-to-demand ratio was computed for each supply location *j,* and in the second step these ratios were summed for each tract *i:*

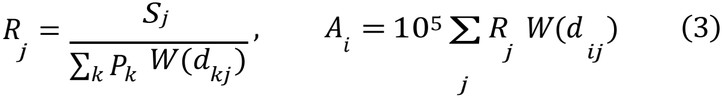

where *S_j_* is the number of pulmonologists at location *j, P_k_* is the population of tract *k,* and *d* is great-circle distance. The score *A_i_* is interpreted as pulmonologists per 100,000 population, adjusted for competition and distance. The primary catchment radius was *d*_0_ = 100 km, reflecting the distances patients travel for specialty care (Croft et al., 2016; Johannson et al., 2021); 50 and 150 km were used in sensitivity analyses. A workload-weighted version scaled each pulmonologist by Medicare beneficiaries served relative to the median, as a proxy for clinical effort. County scores were population-weighted means of tract scores. Distance from each tract to the nearest pulmonologist was also computed and averaged to the county in the same way. Counties were grouped into quartiles of the 100-km score, from Q1 (lowest access) to Q4 (highest).

### 2.4 Covariates

Covariates were the overall percentile of the 2022 CDC/ATSDR Social Vulnerability Index (SVI), which ranks counties from 0 (least vulnerable) to 1 (most vulnerable) on 16 census measures (CDC, 2024; Flanagan et al., 2011), and nonmetropolitan status from the 2023 Rural-Urban Continuum Codes (codes 4 to 9), further divided into counties adjacent to a metropolitan area (codes 4, 6, 8) and remote counties (codes 5, 7, 9) in a sensitivity analysis (*Rural-Urban Continuum Codes | Economic Research Service*, 2024), Supplementary Figure S2. Age was handled through the expected deaths rather than as a covariate.

### 2.5 Censored negative binomial model

Observed deaths *Y_i_* were modeled with a negative binomial distribution with mean *μ_i_* and dispersion *α* (the NB2 form, 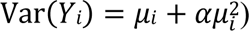 (Hilbe, 2011), with log expected deaths as the offset:

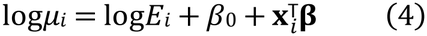

so that exp(β) is a mortality rate ratio (MRR) for age-standardized mortality. Counties with reported or zero counts contribute the usual probability Pr(*Y_i_* = *y_i_*) to the likelihood. A suppressed county is known only to have between 1 and 9 deaths, so it contributes the probability of that interval (Quick, 2019):

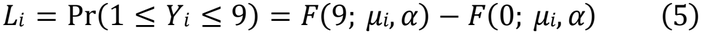

where *F* is the negative binomial cumulative distribution function. Models were fitted by maximum likelihood, and 95% confidence intervals came from the observed information matrix. To show the effect of the conventional practice, the same models were also fitted to reported counties only (Models A and B), and compared with all-county censored models (Models C and D), each unadjusted and adjusted for SVI and nonmetropolitan status.

### 2.6 Bayesian spatial model

Model residuals were spatially autocorrelated (Section 3.4), so a Bayesian model with the BYM2 random effect was fitted to all counties (Besag et al., 1991; Riebler et al., 2016):

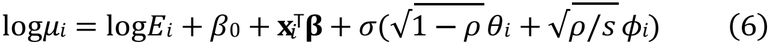

where *θ_i_* is an unstructured standard normal effect, *ϕ_i_* is an intrinsic conditional autoregressive effect defined on queen contiguity among county polygons (2024 TIGER/Line; US Census Bureau, 2024), s is the scaling factor that gives *ϕ* unit marginal variance, *σ* is the total standard deviation of the random effect, and 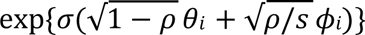 is the share of that variance that is spatially structured. Hawaii and 3 small groups of counties without land neighbors were joined to their nearest county so that the graph was connected. The likelihood was negative binomial with the same censored contribution for suppressed counties as in Equation 5. Priors were *β* ∼ *N*(0,1), *σ* ∼ Half-Normal(1), *ρ* ∼ Beta(0.5,0.5), and *α* ∼ Half-Normal(0.5). A Poisson version with the same random effect was fitted as a sensitivity analysis. For each county, the posterior median of the random effect, exp{*σ*(√(1 − *ρ*) *θ_i_* + √(*ρ*/*s*) *ϕ_i_*)}, gives the residual relative risk not explained by access, SVI, and rurality, and the posterior probability that this relative risk exceeds 1 identifies counties with likely excess risk. Posterior samples were drawn with the No-U-Turn sampler (Hoffman & Gelman, 2014) in PyMC (Abril-Pla et al., 2023) (2 chains, 1,000 to 2,000 warm-up and 1,000 to 2,000 retained draws); all regression coefficients had R̂ ≤ 1.01.

Global Moran’s I was used to test spatial autocorrelation in log SMRs of reported counties and in the residual relative risks, with row-standardized queen weights and 999 permutations (Cliff & Ord, 1981; Moran, 1950). Analyses were done in Python 3.13 with statsmodels 0.15, PyMC 6.5, scikit-learn 1.9, libpysal 4.15, and esda 2.10; maps were made in ArcGIS Pro version 3.8.0 with an Albers equal-area projection.

## 3. Results

### 3.1 Reporting status and data suppression

The 3,131 counties recorded 97,136 IPF deaths in 2018 to 2024, a crude rate of 4.2 per 100,000 person-years. Only 1,542 counties (49.2%) had a reportable count; 1,407 (44.9%) had a suppressed count of 1 to 9 deaths, and 182 (5.8%) had no deaths (Figure 1, Table 1). The reported counties contained 93.5% of national person-years, so the suppressed and zero counties together held only 6.5% of the population but more than half of the territory. Suppression followed a clear geography: it covered most of the Great Plains, the interior Mountain West, west Texas, and much of the interior South, whereas reportable counts dominated the Pacific coast, the Northeast, Florida, and the Great Lakes.

**Figure 1.**
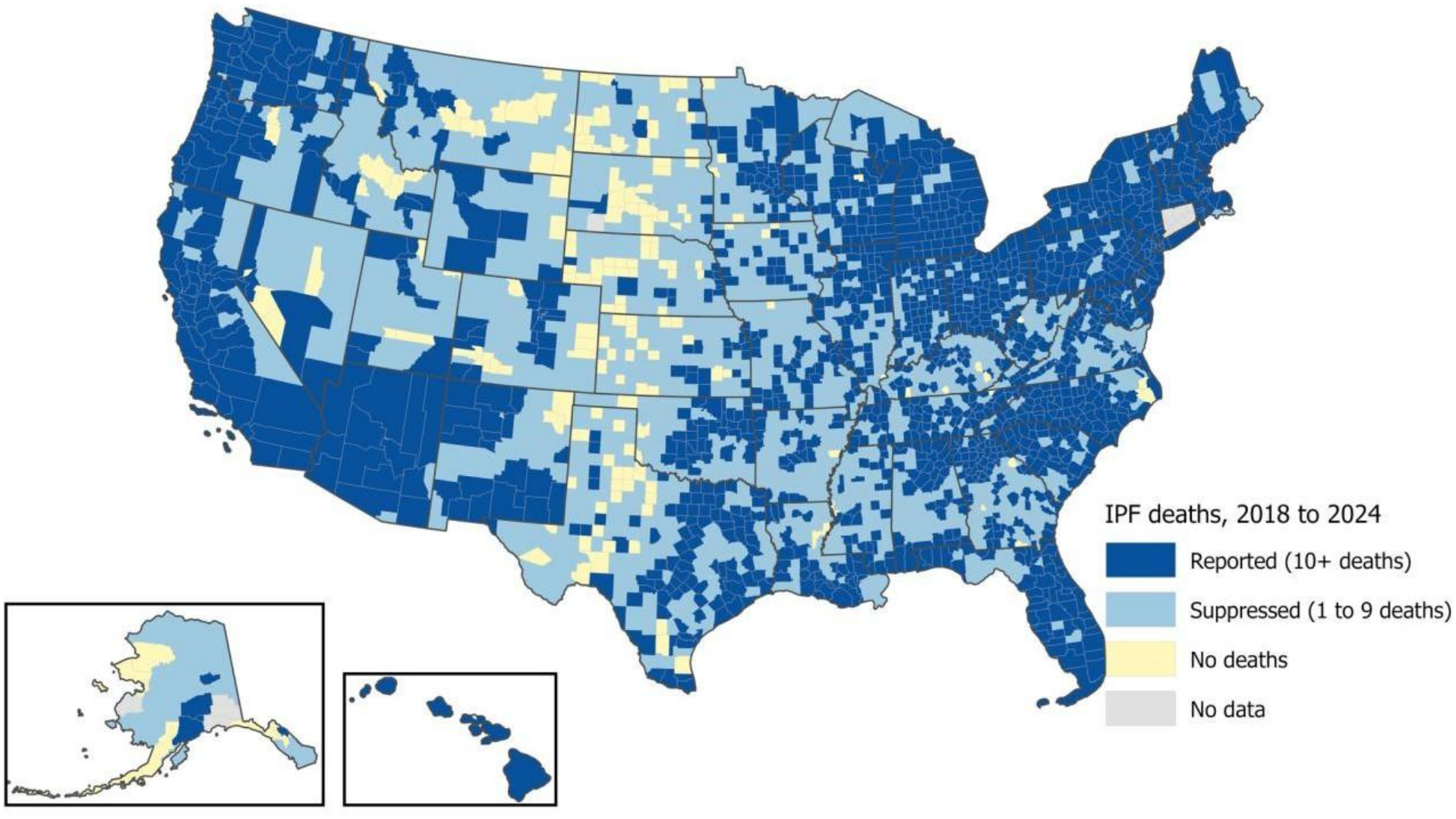
Reporting status of IPF deaths by county, 2018 to 2024. Counties with 1 to 9 deaths are suppressed in CDC WONDER. Gray: no data (Connecticut and 4 counties with changed FIPS codes).

**Table 1.** Characteristics of US counties by IPF death reporting status, 2018 to 2024.

| Characteristic | All counties | Reported (10+ deaths) | Suppressed (1 to 9) | No deaths |
|---|---|---|---|---|
| Counties, n | 3,131 | 1,542 | 1,407 | 182 |
| Person-years, millions | 2,299.7 | 2,149.8 | 145.8 | 4.0 |
| Share of US person-years, % | 100.0 | 93.5 | 6.3 | 0.2 |
| IPF deaths, n | 90,030 (reported only) | 90,030 | 1 to 9 each | 0 |
| Expected deaths, n | 95,583 | 88,388 | 6,975 | 220 |
| Population aged 65+, %, median (IQR) | 20.1 (17.3 to 23.1) | 18.9 (16.4 to 21.5) | 20.9 (18.4 to 23.7) | 24.6 (21.3 to 27.7) |
| Characteristic | All counties | Reported (10+ deaths) | Suppressed (1 to 9) | No deaths |
| SVI percentile, median (IQR) | 0.50 (0.25 to 0.75) | 0.52 (0.30 to 0.75) | 0.50 (0.23 to 0.77) | 0.26 (0.08 to 0.52) |
| Nonmetro counties, n (%) | 1,952 (62.3) | 649 (42.1) | 1,130 (80.3) | 173 (95.1) |
| E2SFCA access (100 km), median (IQR) | 1.70 (0.81 to 2.80) | 2.40 (1.51 to 3.32) | 1.17 (0.42 to 2.14) | 0.00 (0.00 to 0.72) |
| Distance to nearest pulmonologist, km, median (IQR) | 33.4 (13.3 to 58.4) | 14.0 (8.8 to 31.1) | 47.6 (32.9 to 75.7) | 107.1 (70.9 to 162.4) |

*Note.* IPF deaths are underlying-cause deaths (ICD-10 J84.1) pooled for 2018 to 2024; CDC WONDER suppresses county counts of 1 to 9. Expected deaths are from indirect age standardization. E2SFCA access is pulmonologists per 100,000 population within a 100-km Gaussian catchment. IQR = interquartile range; SVI = Social Vulnerability Index. Excludes Connecticut and 4 counties with changed FIPS codes.

The counties that suppression removed were those where access was the central question (Table 1). Of the suppressed counties, 80.3% were nonmetropolitan, as were 95.1% of zero-death counties, compared with 42.1% of reported counties. The median distance to the nearest pulmonologist was 14.0 km in reported counties, 47.6 km in suppressed counties, and 107.1 km in zero-death counties, and the median E2SFCA access score fell from 2.40 to 1.17 to 0.00. As a result, only 15.8% of counties in the lowest access quartile had a reportable count, compared with 44.8% in Q2, 60.5% in Q3, and 75.9% in Q4.

Figure 2 shows why this matters. Each reported county is plotted by its expected deaths and observed SMR. Because a county must record at least 10 deaths to be reported, a county with *E_i_* expected deaths is visible only if its SMR exceeds *10/E_i_.* Counties with fewer than 10 expected deaths, which are mostly small, rural, and far from specialists, therefore enter a reportable-only analysis only when their mortality is unusually high. Among reported counties, the pooled SMR was 1.26 in the lowest access quartile and 0.98 in the highest.

**Figure 2.**
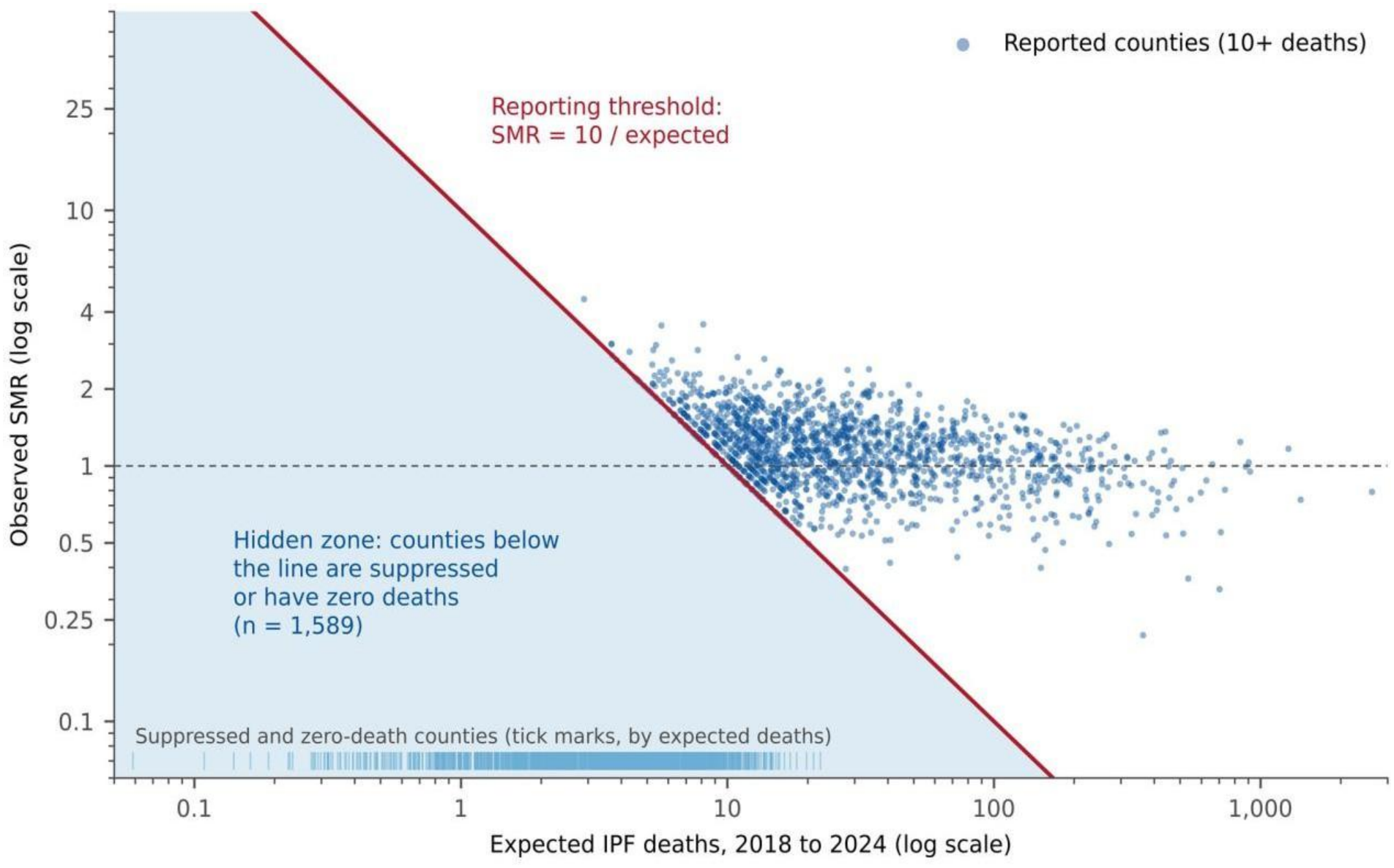
Observed standardized mortality ratio (SMR) by expected IPF deaths for reported counties. The red line marks the reporting threshold (SMR = 10 / expected deaths); counties below it are suppressed or have zero deaths and are invisible to a reportable-only analysis. Ticks along the bottom show the expected deaths of those counties.

### 3.2 Spatial access to pulmonologists

The median county E2SFCA score was 1.70 pulmonologists per 100,000 population (interquartile range [IQR], 0.81 to 2.80), and the median distance to the nearest pulmonologist was 33.4 km (IQR, 13.3 to 58.4) (Figure 3). High access formed continuous regions around the metropolitan corridors of the Northeast, the Great Lakes, the Southeast Piedmont, Florida, and the Gulf Coast, and around isolated western cities such as Denver, Salt Lake City, Phoenix, and Seattle. Large contiguous areas of the northern Great Plains, Nevada, Utah, eastern Oregon, and west Texas were more than 100 km from the nearest pulmonologist. Because catchments cross county lines, counties next to well-supplied cities had substantial access even without a resident pulmonologist, which a county count would classify as having none.

**Figure 3.**
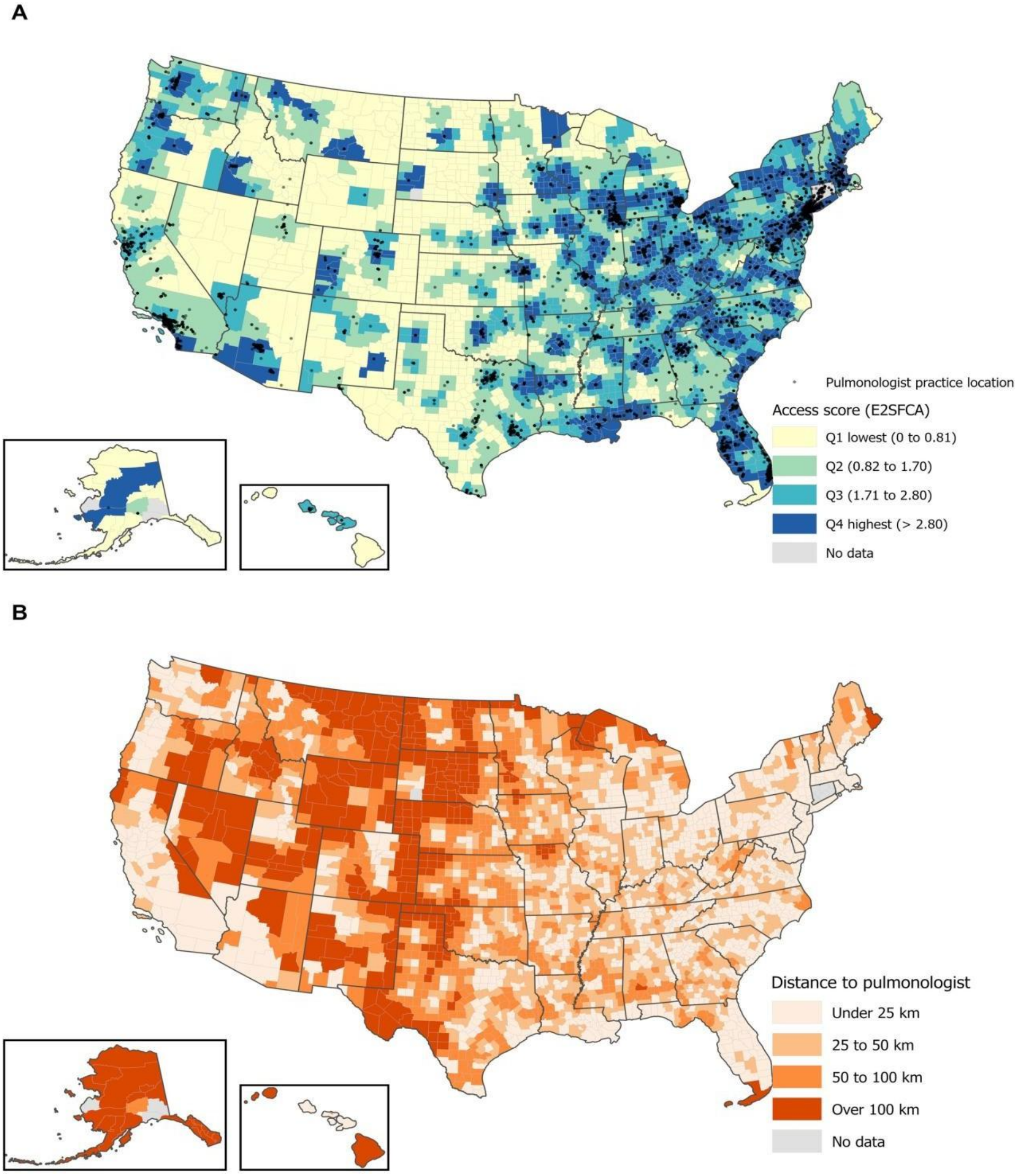
Spatial access to pulmonologists, 2021. (A) E2SFCA access score (100-km Gaussian catchment), in quartiles, with pulmonologist practice locations. (B) Population-weighted distance to the nearest pulmonologist

### 3.3 Access and IPF mortality

Restricting the analysis to reported counties reproduced the conventional result (Table 2, Figure 4). In Model A, age-standardized mortality in the lowest access quartile was 17% higher than in the highest (MRR, 1.17; 95% CI, 1.09 to 1.25), with a graded excess in Q2 (1.10). Adjustment for SVI and rurality in Model B attenuated the Q1 estimate to 1.06 (95% CI, 0.99 to 1.14) and assigned a large excess to nonmetropolitan counties (MRR, 1.16; 95% CI, 1.11 to 1.20).

**Table 2.** Mortality rate ratios for IPF by pulmonologist access quartile under 5 modeling approaches, US counties, 2018 to 2024.

| Variable | A. Reported only, unadjusted | B. Reported only, adjusted | C. All, censored, unadjusted | D. All, censored, adjusted (main) | E. BYM2 spatial, adjusted |
|---|---|---|---|---|---|
| Q1 (lowest access) | 1.17 (1.09 to 1.25) | 1.06 (0.99 to 1.14) | 0.96 (0.91 to 1.02) | 0.92 (0.87 to 0.98) | 0.92 (0.87 to 0.97) |
| Q2 | 1.10 (1.05 to 1.15) | 1.04 (0.99 to 1.09) | 1.03 (0.99 to 1.07) | 1.00 (0.96 to 1.05) | 1.00 (0.96 to 1.05) |
| Q3 | 1.02 (0.98 to 1.06) | 0.99 (0.95 to 1.03) | 0.99 (0.96 to 1.03) | 0.98 (0.94 to 1.01) | 0.98 (0.94 to 1.01) |
| Q4 (highest access) | 1 [Reference] | 1 [Reference] | 1 [Reference] | 1 [Reference] | 1 [Reference] |
| SVI, per 0.1 |  | 1.001 (0.995 to 1.007) |  | 1.005 (1.000 to 1.011) | 1.005 (1.000 to 1.011) |
| Nonmetro (vs metro) |  | 1.16 (1.11 to 1.20) |  | 1.06 (1.02 to 1.09) | 1.06 (1.02 to 1.09) |
| Counties, n | 1,542 | 1,542 | 3,131 | 3,131 | 3,131 |

*Note.* Values are mortality rate ratios (95% CI) for age-standardized mortality; Model E reports posterior medians and 95% credible intervals. Models A and B include only counties with 10 or more deaths. Models C to E include all counties, treating suppressed counts as censored between 1 and 9. Adjusted models include SVI (per 0.1) and nonmetropolitan status; Model E adds a BYM2 spatial random effect. Access quartiles of the 100-km E2SFCA score: Q1, 0 to 0.81; Q2, 0.82 to 1.70; Q3, 1.71 to 2.80; Q4, above 2.80.

**Figure 4.**
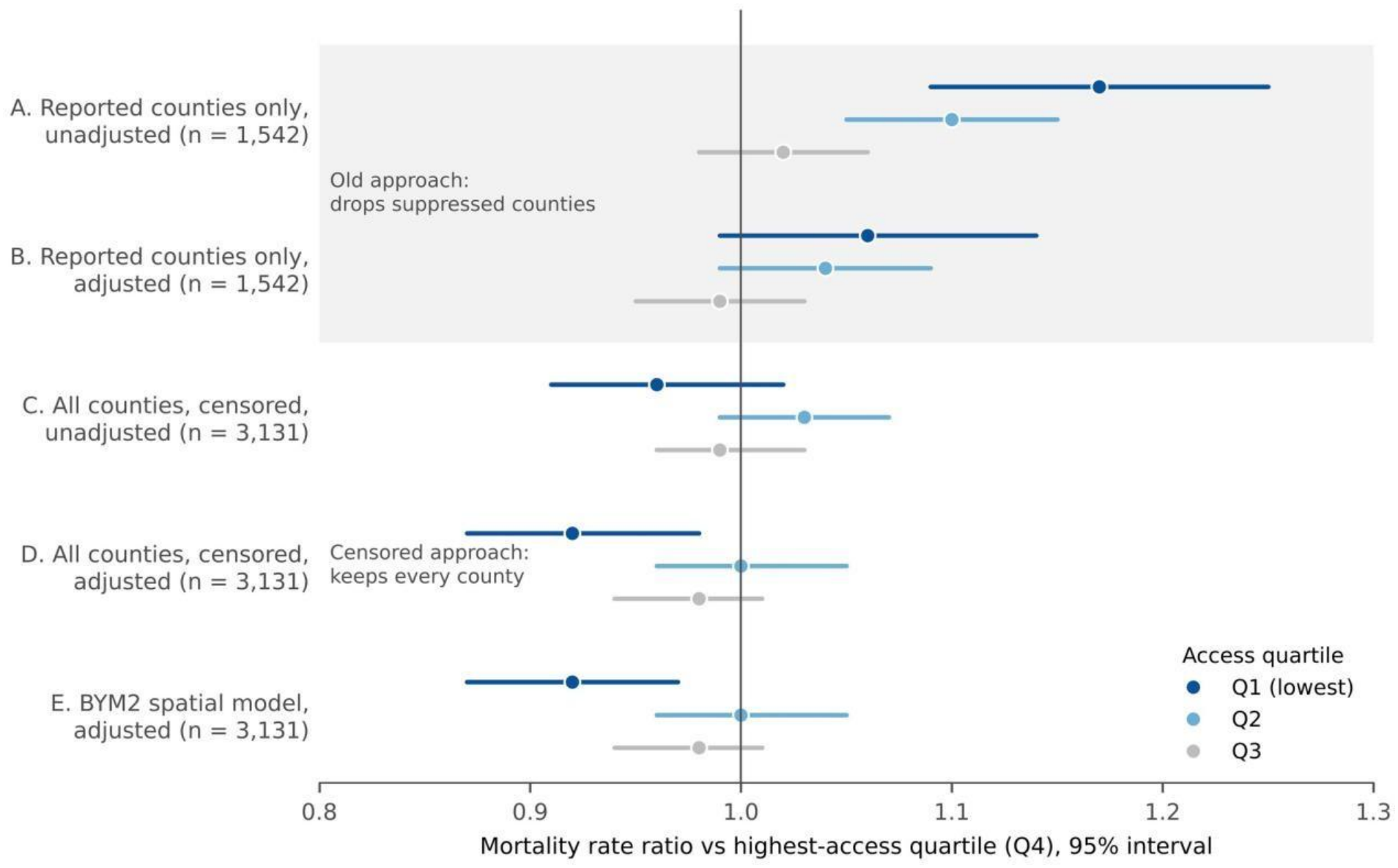
Mortality rate ratios for access quartiles Q1 to Q3 relative to the highest-access quartile (Q4) under 5 modeling approaches. Shaded rows drop suppressed counties; unshaded rows keep every county as censored observations.

Retaining all 3,131 counties through the censored likelihood changed the direction of the access estimates. Without adjustment (Model C), the lowest access quartile had an MRR of 0.96 (95% CI, 0.91 to 1.02). After adjustment for SVI and rurality (Model D, the main model), mortality in the lowest access quartile was 8% lower than in the highest (MRR, 0.92; 95% CI, 0.87 to 0.98; *P* = .006), while Q2 (1.00) and Q3 (0.98) did not differ from Q4. Nonmetropolitan counties had modestly higher mortality (MRR, 1.06; 95% CI, 1.02 to 1.09), and SVI had a small positive association (MRR per 0.1 increase, 1.005; 95% CI, 1.000 to 1.011). Once age structure was handled through expected deaths, overdispersion was low (α = 0.069).

The BYM2 spatial model gave the same estimates (Model E): MRR 0.92 (95% credible interval, 0.87 to 0.97) for the lowest access quartile and 1.06 (1.02 to 1.09) for nonmetropolitan counties. The direction and size of the access association held across all sensitivity analyses (Table 3). The lowest-access MRR was 0.89 with a 50-km catchment, 0.94 with a 150-km catchment, and 0.94 with workload-weighted supply. Each halving of the access score was associated with 2% lower mortality (MRR, 0.98; 95% CI, 0.97 to 0.99), and each additional 10 km to the nearest pulmonologist with 0.6% lower mortality (MRR, 0.994; 95% CI, 0.989 to 0.998). The Poisson BYM2 model gave 0.92 (0.87 to 0.98). The rural excess was concentrated in nonmetropolitan counties adjacent to metropolitan areas (MRR, 1.07; 95% CI, 1.03 to 1.11) rather than remote counties (1.03; 0.97 to 1.08). When population rather than expected deaths was used as the offset, the lowest-access estimate moved above 1 (MRR, 1.04), showing that county age structure confounds unstandardized comparisons.

**Table 3.** Sensitivity of the association between pulmonologist access and IPF mortality.

| Specification | MRR (95% CI) |
|---|---|
| Main model, 100 km catchment (Q1 vs Q4) | 0.92 (0.87 to 0.98) |
| 50 km catchment (Q1 vs Q4) | 0.89 (0.83 to 0.95) |
| 150 km catchment (Q1 vs Q4) | 0.94 (0.89 to 0.99) |
| Workload-weighted supply, 100 km (Q1 vs Q4) | 0.94 (0.89 to 0.99) |
| Per halving of access score | 0.98 (0.97 to 0.99) |
| Per 10 km to nearest pulmonologist | 0.994 (0.989 to 0.998) |
| Rurality split by metro adjacency (Q1 vs Q4) | 0.93 (0.88 to 0.99) |
| Population offset, no age standardization, unadjusted (Q1 vs Q4) | 1.04 (0.97 to 1.11) |
| BYM2 spatial, per halving of access | 0.98 (0.97 to 0.99) |
| BYM2 spatial, Poisson likelihood (Q1 vs Q4) | 0.92 (0.87 to 0.98) |

*Note.* All specifications include all 3,131 counties with suppressed counts treated as censored and adjust for SVI and nonmetropolitan status unless stated. Workload weighting scales each pulmonologist by Medicare beneficiaries served relative to the median.

### 3.4 The geography of unexplained risk

Age-standardized mortality was spatially clustered: Moran’s I for log SMRs among reported counties was 0.324 (pseudo *P* = .001), and the residual relative risks from the spatial model retained a Moran’s I of 0.273 (pseudo *P* = .001). After accounting for access, SVI, and rurality, 360 counties had at least a 90% posterior probability of excess risk and 227 had less than a 10% probability (Figure 5). Excess risk concentrated in 4 regions: the Four Corners area of northeastern Arizona and northwestern New Mexico; lower Michigan, Indiana, and Ohio; the Carolinas and adjacent Georgia and Tennessee; and south Texas. By state, North Carolina and Michigan (32 counties each), Texas (29), Ohio (28), and Indiana (23) had the most counties with likely excess risk. Lower-than-expected risk clustered in coastal California, Colorado’s Front Range, and the Boston to New York corridor, with California (19), New York (16), and Pennsylvania (15) contributing the most counties. Smoothing stabilized the many small counties whose observed SMRs swung widely in the raw map (Supplementary Figure S1).

**Figure 5.**
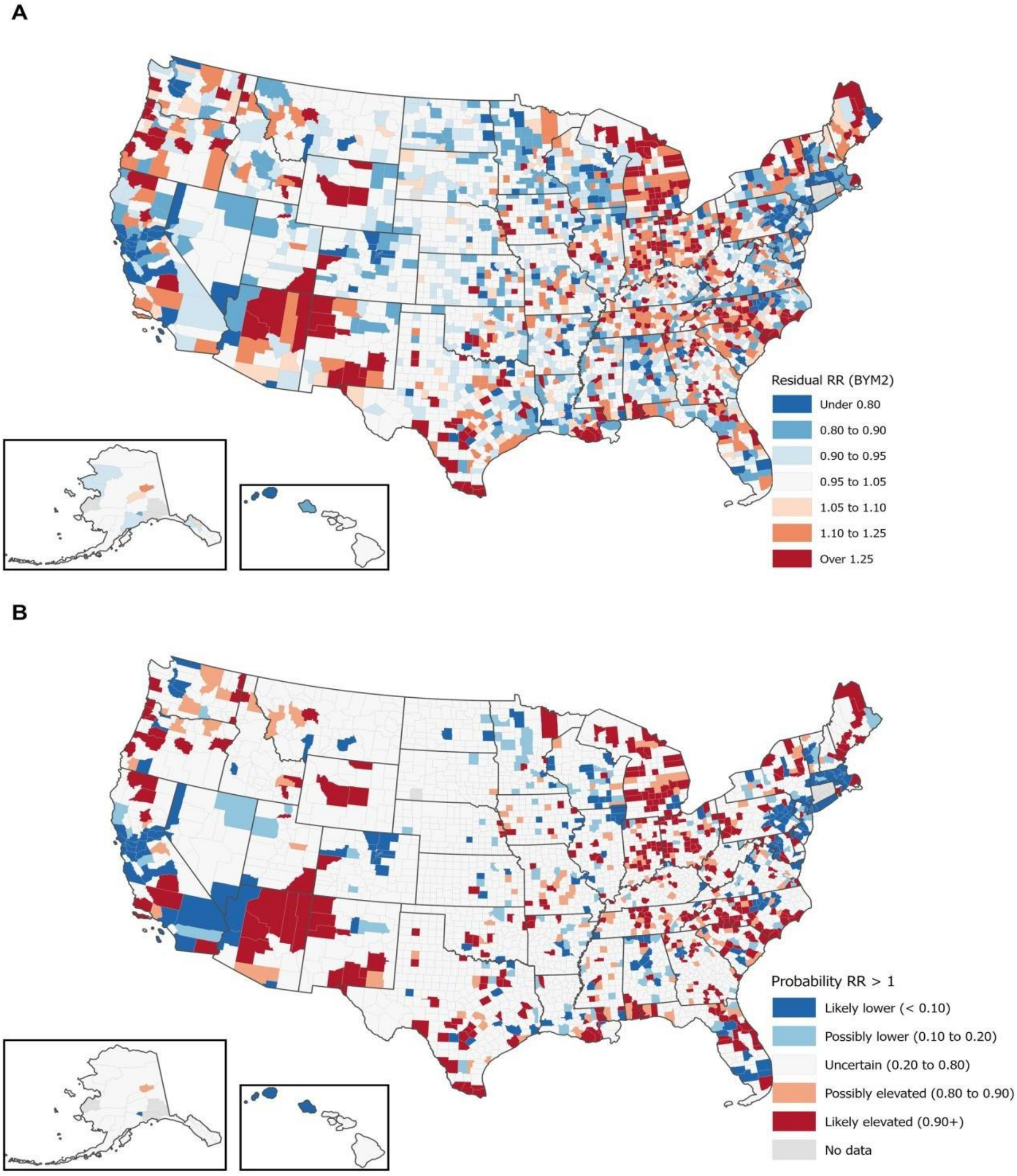
Residual geography of IPF mortality from the BYM2 model after adjustment for access, social vulnerability, and rurality. (A) Posterior median residual relative risk. (B) Posterior probability that the residual relative risk exceeds 1.

## 4. Discussion

### 4.1 A disparity manufactured by suppression

The central finding of this study is methodological, and it has substantive consequences. Analyzing only counties with reportable IPF counts, the standard practice with CDC WONDER, produced a 17% excess of IPF mortality in the counties with the poorest access to pulmonologists. That excess did not survive the inclusion of the counties that suppression removed. The mechanism is visible in Figure 2. The reporting threshold is a function of both population and mortality, so for small counties it acts as a filter on the outcome. Low-access counties are disproportionately small, so the filter retains the low-access counties whose rates happened to be high and discards those whose rates were average or low. This is selection on a common effect of exposure and outcome, the structure that defines selection bias (Hernán et al., 2004), and it operates here through a geographic rule: suppression thresholds fall hardest on sparsely populated places. The pattern is a variant of the small-number problem familiar to health geographers, in which rates for small areas are both unstable and, once filtered, systematically distorted (Kramer, 2023).

Because the same rule applies to every cause of death in CDC WONDER, the problem is not specific to IPF. Any county-level study of a rare or moderately rare outcome that drops suppressed counties and relates mortality to a rural or remote exposure is at risk of the same bias, and the direction of that bias favors finding a rural or low-access disadvantage. The solution is straightforward. A suppressed count is not missing information; it is an interval. Treating it as censored retains half of the nation’s counties in this study at almost no computational cost, consistent with earlier work showing the value of censored and spatial models for CDC WONDER data (Quick, 2019). Pooling years before querying, standardizing by age with expected deaths, and showing suppressed counties on maps rather than leaving them blank are simple additions to that practice.

### 4.2 Lower recorded mortality where specialists are scarce

With every county retained, the lowest-access counties recorded about 8% fewer IPF deaths than expected relative to the best-served counties. The most plausible explanation is diagnostic under-ascertainment rather than a protective effect of distance. IPF requires specialist evaluation, imaging, and often multidisciplinary review for a confident diagnosis, and it is frequently misdiagnosed at first (Lamas et al., 2011). Death certificates are insensitive for interstitial lung disease: in one population-based registry, an interstitial lung disease appeared anywhere on the death certificate for fewer than half of patients who died with the condition (Coultas & Hughes, 1996). Where no pulmonologist has seen the patient, a death from IPF is more likely to be recorded as heart failure, chronic obstructive pulmonary disease, or unspecified respiratory failure. Access to pulmonologists may therefore have 2 opposing effects on recorded IPF mortality. Better access may lengthen survival, which lowers deaths, while it also raises the probability that a death is correctly attributed to IPF. The net pattern observed here suggests that the second effect dominates at the county scale. If so, the true burden of IPF in remote areas is underestimated, and the observed rural excess of 6% is a lower bound.

This interpretation remains a hypothesis. It predicts that low-access counties should have relatively more deaths coded to unspecified interstitial lung disease (ICD-10 J84.9) or other nonspecific respiratory causes, a prediction that can be tested with the same censored framework. It is also consistent with the geography of residual risk: the rural excess was concentrated in nonmetropolitan counties adjacent to metropolitan areas, where residents can reach specialists and a diagnosis is more likely to be recorded, rather than in remote counties.

### 4.3 The residual map

The residual map identifies places where IPF mortality exceeds what access, social vulnerability, and rurality predict. The Four Corners cluster coincides with a region of mining, including historical uranium mining, and other dust-generating occupations, and the cluster across lower Michigan, Indiana, and Ohio overlaps a long history of metalworking and manufacturing; occupational dust, metal, and agricultural exposures are established risk factors for IPF (Gandhi et al., 2024; Park et al., 2021). These associations are offered as hypotheses for targeted study rather than explanations. The low-risk regions in coastal California and the large northeastern metros may partly reflect population composition, because IPF is more common among older White men and the models did not standardize for sex or race and ethnicity. The spatial structure of the residuals is itself informative: unexplained risk is not scattered randomly across counties but organized into regions, which points to shared regional exposures, referral networks, or coding practices that operate across county lines.

### 4.4 Contributions to health geography

The study contributes in 3 ways. First, it shows that the geography of data suppression is itself a source of bias in spatial epidemiology, one that can reverse the sign of an association. Second, it replaces container-based counts of specialists with a spatial accessibility measure for every county in the nation, using public supply data and tract-level demand, and shows that the access association is robust to catchment size and workload weighting. Third, it combines censored likelihoods with a BYM2 spatial model so that every county contributes to both estimation and mapping, producing a residual risk surface that includes the counties conventional analyses leave blank.

### 4.5 Limitations

The ecological design cannot show that any individual’s death was affected by access. Supply was measured for a single year (2021) and includes only clinicians who billed Medicare Part B for at least 11 beneficiaries, so pulmonologists who serve only younger, Veterans Affairs, or uninsured patients are missed, and ZIP-level geocoding and straight-line distances approximate true travel. ICD-10 code J84.1 includes fibrosing interstitial lung diseases other than IPF, and only underlying causes were counted. Expected deaths were standardized for age but not sex or race and ethnicity. The censored likelihood assumes that suppressed counts lie between 1 and 9, which is true by design, but it cannot recover the information lost to suppression. In the spatial model, the split between structured and unstructured variance was weakly identified, although the regression estimates were stable across specifications. Connecticut and 4 counties with changed codes were excluded. Finally, the under-ascertainment explanation was not directly tested.

### 4.6 Conclusion

Dropping counties with suppressed death counts, a routine step in county mortality research, created an apparent excess of IPF mortality in places with poor access to pulmonologists. Retaining those counties as censored observations removed the excess and revealed slightly lower recorded mortality where specialists are scarce, a pattern consistent with under-recognition of IPF on death certificates. The geography of what is suppressed shapes the geography of what is found. Researchers mapping mortality from public data should model suppressed counts rather than discard them, and policies to extend pulmonary care into remote regions may improve not only the treatment of IPF but also its recognition.

## Data Availability

All data analyzed in this study come from publicly available sources: county-level mortality for idiopathic pulmonary fibrosis (ICD-10 J84.1) from CDC WONDER; air quality monitoring data from the U.S. EPA Air Quality System; demographic and socioeconomic variables from the American Community Survey; the CDC/ATSDR Social Vulnerability Index; and USDA Rural-Urban Continuum Codes. Mortality counts for small numbers are suppressed by CDC WONDER and are not reported here. The analysis code and derived county-level dataset used to produce the results are available at [repository link]

https://wonder.cdc.gov

https://www.census.gov/programs-surveys/acs

## Supplementary material

**Supplementary Figure S1.**
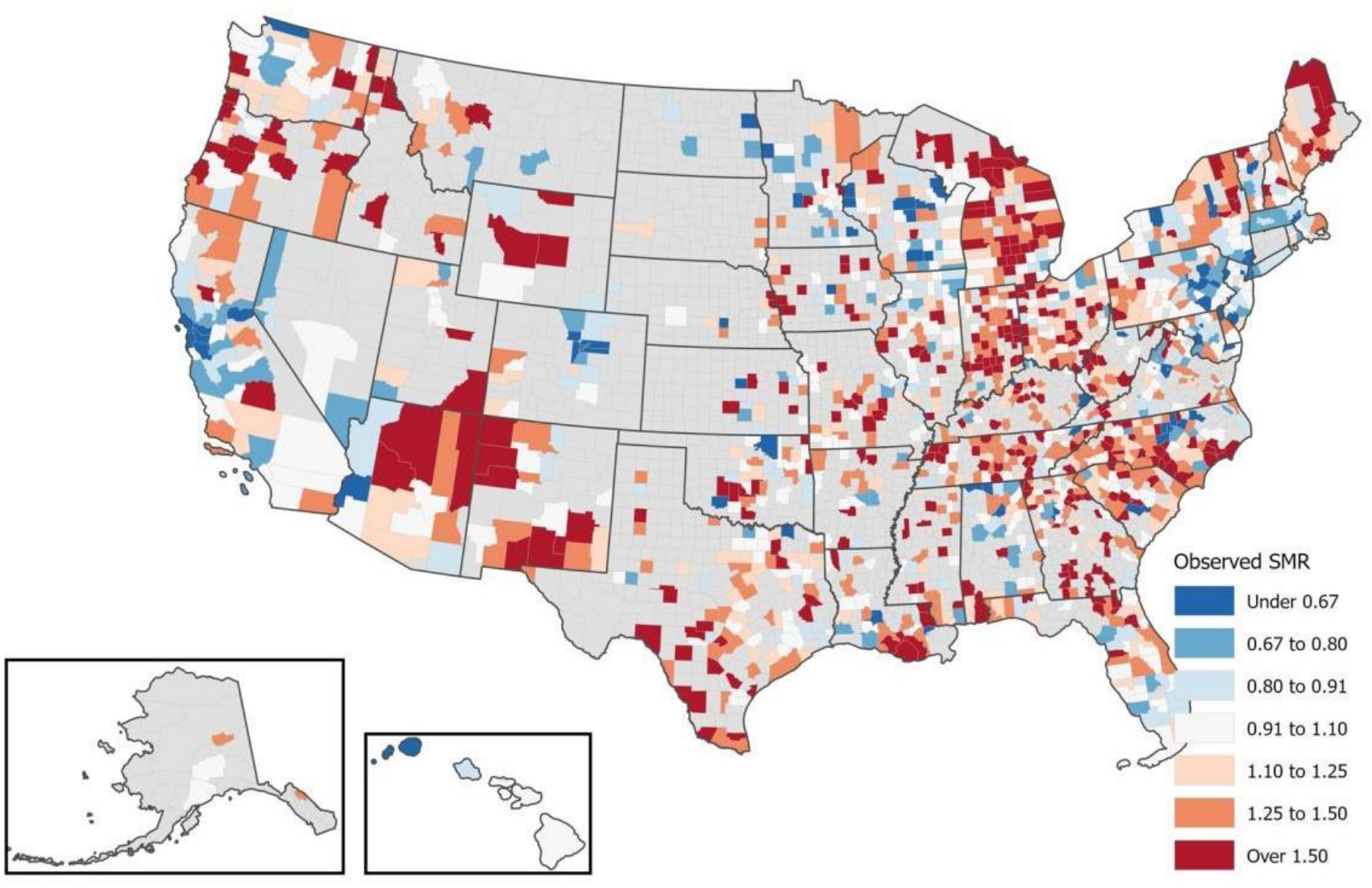
Observed standardized mortality ratio (SMR) for counties with reportable counts, 2018 to 2024. Gray: suppressed, zero, or no data.

**Supplementary Figure S2.**
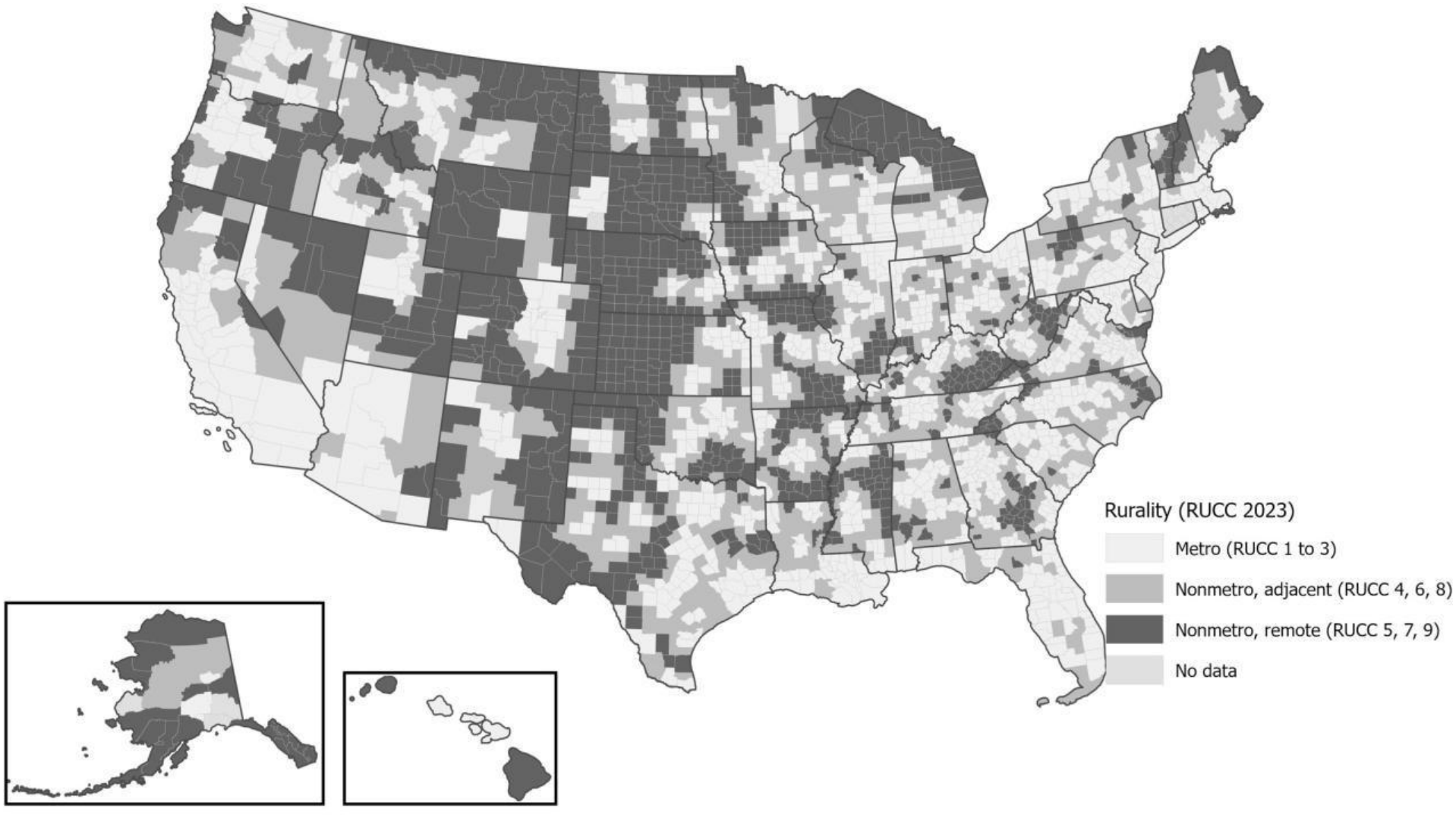
Rurality by 2023 Rural-Urban Continuum Codes.

